# Potential Clinical and Economic Consequences of Removing Colorectal Cancer Screening from Medicare Advantage Star Ratings

**DOI:** 10.64898/2026.12.18.26370907

**Authors:** A. Mark Fendrick, Thomas F. Imperiale, Vahab Vahdat, Chris Estes, John B. Kisiel, Paul J. Limburg

**Author notes:** **Corresponding author:** A. Mark Fendrick, M.D., Division of General Medicine, Department of Internal Medicine, University of Michigan, Ann Arbor, MI.

## Abstract

The Centers for Medicare & Medicaid Services (CMS) has proposed removing colorectal cancer (CRC) screening from Medicare Advantage Star Ratings. Evidence from other quality programs suggests that performance can decline once financial incentives are withdrawn. We used the CRC-AIM microsimulation model to estimate the lifetime clinical and economic effects of reduced screening participation in a population the size of current Medicare Advantage enrollment (35.2 million). A sustained 1% relative reduction in screening participation was projected to result in 2.6% more CRC cases, 3.0% more CRC deaths, and $1.57 billion in additional treatment expenditures. Removing the measure could slow recent progress in CRC incidence and mortality. These findings may inform public comment on the proposed rule.

---

Level 1 evidence proves that screening reduces colorectal cancer (CRC) incidence through detection and removal of precancerous lesions and by early detection of cancer.^1^ On November 25, 2026, the Centers for Medicare & Medicaid Services (CMS) proposed removing CRC and breast cancer screening from Medicare Advantage Star Ratings beginning in measurement year 2028 (2030 Star Ratings), emphasizing clinical outcomes over process measures.^2^ Although coverage and public reporting would continue, removing quality-based incentives may weaken screening promotion and uptake. Evidence from other quality programs suggests that performance may decline following withdrawal of incentives.^3^ For example, a *New England Journal of Medicine* study tracking over 2,800 English primary care practices found immediate reductions across all 12 quality indicators in the first year after the UK’s Quality and Outcomes Framework (QOF) stopped paying for them.^3^ Likewise, a Kaiser Permanente study saw gradual declines in diabetic retinopathy screening (~8%) and cervical cancer screening (~4%) after facility-level incentives were removed.^4^ While these examples may not be directly applicable to CMS, we built on prior modeling studies^5,6^ to estimate the lifetime clinical and economic consequences of potentially reduced CRC screening participation.

Using the calibrated and validated Colorectal Cancer and Adenoma Incidence and Mortality (CRC-AIM) microsimulation model,^6^ we evaluated relative reductions in 1% increments from baseline screening participation among Medicare Advantage beneficiaries aged 65–75,^7,8^ estimating lifetime CRC cases, CRC-related deaths, life-years lost, and CRC treatment expenditures in a modeled population of 35.2 million, corresponding in size to total 2026 Medicare Advantage enrollment.^9^ A 1% relative reduction means that 1% of individuals who would otherwise undergo screening are not screened throughout the modeled screening period (e.g., a baseline participation rate of 85.6% would decrease to 84.7%). We used the proportion up to date with screening as a proxy for sustained screening participation with individuals receiving either annual fecal immunochemical testing (FIT), triennial multitarget stool DNA (mt-sDNA) testing, or decennial colonoscopy (Table 1). The model assumed no modality switching and full adherence to the assigned screening schedule through age 75. Individuals in the no-screening strategy were assumed never to have been screened. Outcomes were accumulated over each individual’s modeled lifetime, including years after screening ends, rather than over a single year.

**Table 1.** Projected lifetime outcomes for a population of 35.2 million individuals, scaled to total Medicare Advantage enrollment.

| **Outcome** | **Baseline** | **1% reduction** | **5% reduction** | **10% reduction** |
|---|---|---|---|---|
| Relative reduction in screening participation | 0% | 1% | 5% | 10% |
| CRC cases | 806,623 | 827,578 | 911,398 | 1,016,173 |
| **Additional CRC cases** | **—** | **20,955 (+2.6%)** | **104,775 (+13.0%)** | **209,550 (+26.0%)** |
| CRC deaths | 330,190 | 340,235 | 380,414 | 430,637 |
| **Additional CRC deaths** | **—** | **10,045 (+3.0%)** | **50,223 (+15.2%)** | **100,446 (+30.4%)** |
| Life-years lost vs. baseline | — | 117,150 | 585,752 | 1,171,505 |
| CRC treatment costs, \$M | 87,760.1 | 89,329.3 | 95,606.0 | 103,452.0 |
| **Additional CRC treatment costs, \$M** | **—** | **1,569.2 (+1.8%)** | **7,846.0 (+8.9%)** | **15,692.0 (+17.9%)** |

Note: Parenthetical values represent relative changes from baseline. Counts and differences were rounded independently. Costs are aggregate CRC treatment expenditures in US dollars in millions. Baseline participation of 85.6% among Medicare Advantage beneficiaries aged 65–75 was informed by the 2023 National Health Interview Survey (Table 2 of Sabatino et al.).<sup>7</sup> National Cancer Institute utilization estimates for adults aged 50–75 informed the approximate modeled modality distribution: colonoscopy (68.0%), fecal immunochemical testing (5.5%), multitarget stool DNA (12.0%, modeled as next-generation mt-sDNA), and no screening (14.4%).<sup>8</sup> Reductions were applied proportionally across screening modalities, reallocating individuals to the no-screening strategy over the modeled screening period. Modality-specific outcomes for screening between the recommended ages of 45 and 75 years were weighted by scenario-specific population shares and scaled to a population of 35.2 million.

For a sustained 1% relative reduction from baseline screening participation in this modeled cohort of 35.2 million US-based individuals, the model projected 20,955 additional CRC cases, 10,045 additional CRC deaths, and $1.57 billion in additional CRC treatment expenditures over the cohort’s lifetime, all of which could otherwise be avoided by maintaining current levels of screening. These outcomes are conditional on the modeled reduction in screening participation. The impact of 5% and 10% reductions (the ranges of declines reported in the Kaiser Permanente study above) on additional CRC cases, CRC deaths, and treatment expenditures is presented in Table 1 and Figure 1.

**Figure 1.**
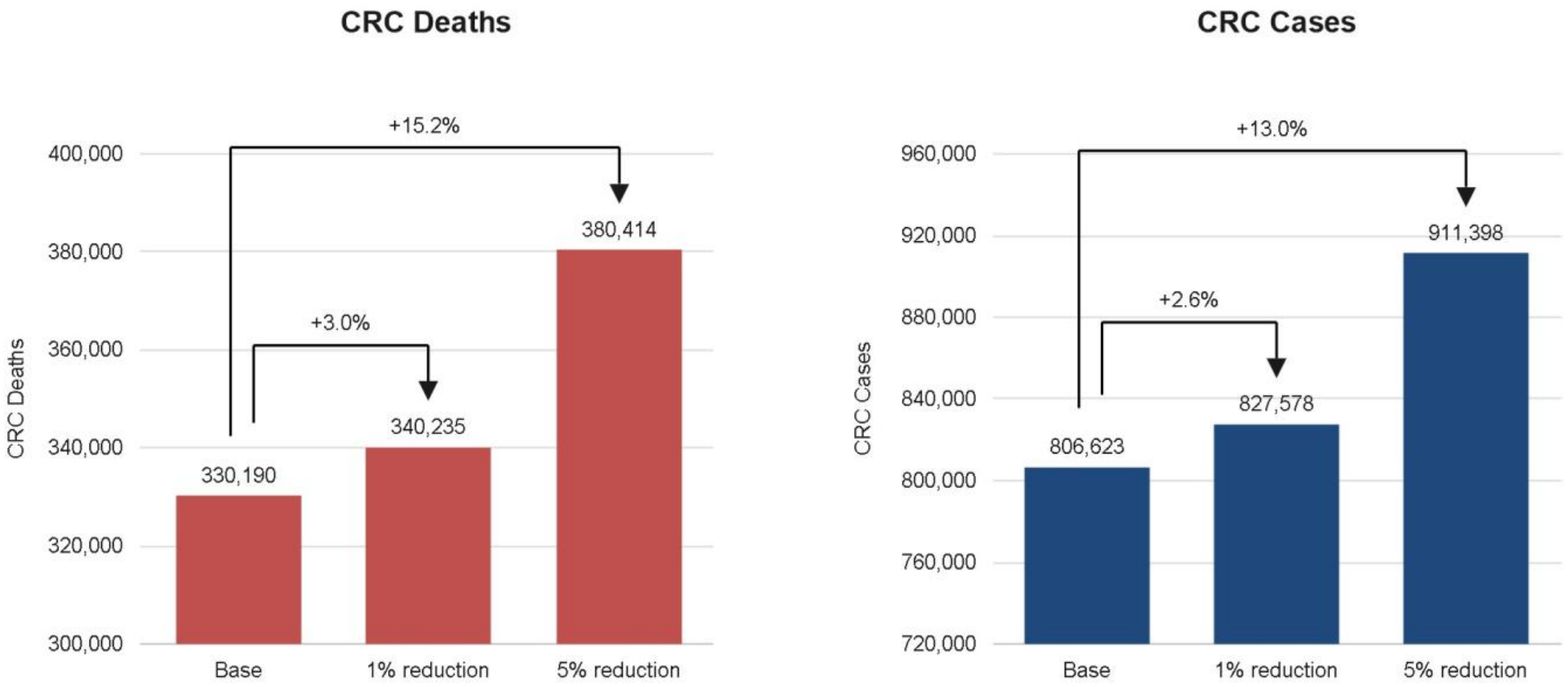
Projected Lifetime Increases in Colorectal Cancer (CRC) Deaths and CRC Cases following 1% and 5% Relative Reductions in Colorectal Cancer Screening Participation

CRC screening is among the preventive services for which existing CMS policies encourage Medicare beneficiaries to increase uptake and complete the diagnostic continuum by eliminating patient out-of-pocket costs associated with their use. Moreover, the National Committee for Quality Assurance (NCQA) introduced a new HEDIS measure for MY2027, Follow-Up After Positive Colorectal Cancer Non-Invasive Screening Test (COF-E), assessing colonoscopy completion within 180 days of a positive stool-based CRC screening test among adults aged 45-75.^10^ This measure complements CRC screening by emphasizing completion of the screening episode, including diagnostic colonoscopy after a positive stool-based test.

The present study suggests that removing Star Ratings incentives for screening could undermine progress across the screening continuum. We support CMS’s emphasis on patient outcomes and recommend retaining CRC screening in the Star Ratings program. Among US adults aged 65 years or older, CRC incidence declined by 21% from 2012 to 2023 and mortality declined by 23% from 2012 to 2024, following the introduction of Star Ratings financial incentives in 2012.^11^ Although these trends cannot be attributed to Star Ratings alone, they provide important context for the proposed removal of screening incentives. These estimated findings demonstrate that nominal declines in screening potentially resulting from the removal of financial incentives have the potential to significantly mitigate recent advances in the prevention and early detection of CRC. Our analysis used simplifying assumptions regarding sustained screening and prior screening history. Individuals who were reallocated to the no-screening strategy were assumed never to have undergone CRC screening. In clinical practice, however, reductions in screening participation may also occur among previously screened individuals who delay or discontinue subsequent screening. Because these individuals may retain benefits from prior screening, particularly through the removal of precancerous lesions, our analysis may overestimate the adverse clinical and economic consequences of reduced screening participation among these individuals. Alternative scenarios accounting for prior screening among those who discontinue screening were not evaluated; thus, our estimates should not be interpreted as a minimum impact of the proposed policy. The modeled modality distribution was based on national estimates rather than Medicare Advantage-specific utilization, and alternative modality mixes were not evaluated. Changes in surveillance and diagnostic follow-up adherence were not evaluated separately. Extrapolation to total Medicare Advantage enrollment, which includes individuals outside the modeled screening age range, illustrates the potential magnitude of the impact rather than a population-specific forecast. Broader societal costs, including productivity losses and caregiver burden, were not captured, likely underestimating the negative potential population-based effects. Moreover, reduced outreach could exacerbate existing screening disparities.^7^

Although the magnitude of any policy-induced decline in CRC screening remains unknown, our analysis illustrates that sustained reductions in screening participation under the modeled assumptions could result in substantial losses in cancer prevention benefits and increases in downstream CRC treatment expenditures. These potential unintended consequences warrant careful evaluation before implementation of the proposed policy change.

## Declaration of financial/other relationships

AMF has been a consultant for AbbVie, Amgen, Centivo, Community Oncology Association, Covered California, Emblem Health, Exact Sciences (now Abbott), Freedman Health, GRAIL, Harvard University, Health & Wellness Innovations, Health at Scale Technologies, MedZed, Penguin Pay, Risalto, Sempre Health, the State of Minnesota, U.S. Department of Defense, Virginia Center for Health Innovation, Wellth, and Zansors; has received research support from the Agency for Healthcare Research and Quality, Gary and Mary West Health Policy Center, Arnold Ventures, National Pharmaceutical Council, Patient-Centered Outcomes Research Institute, Pharmaceutical Research and Manufacturers of America, the Robert Wood Johnson Foundation, the State of Michigan, and the Centers for Medicare and Medicaid Services. TFI has received research grants from Exact Sciences (now Abbott). VV, CE, and PJL are employees of Exact Sciences (now Abbott) and own stock, stock options, or restricted stock units. JBK received research support from Exact Sciences (now Abbott), paid to Mayo Clinic, and is an inventor of intellectual property licensed to Exact Sciences for which he may receive royalties, paid to Mayo Clinic. All authors approved the final version to be published and agree to be accountable for all aspects of the work.

## Author contributions

AMF: conceptualization, investigation, methodology, writing – original draft, and writing – review & editing. TFI: investigation, methodology, writing – original draft, and writing – review & editing. VV: conceptualization, data curation, formal analysis, validation, investigation, methodology, writing – original draft, and writing – review & editing. CE: data curation, formal analysis, investigation, and methodology. JBK: investigation, methodology, visualization, writing – original draft, and writing – review & editing. PJL: formal analysis, validation, investigation, methodology, writing – original draft, and writing – review & editing. All authors approved the final version to be published and agree to be accountable for all aspects of the work.

## Acknowledgements

No assistance in the preparation of this article is to be declared.

## Data availability statement

Model inputs were drawn from the published sources cited in this article. Model outputs supporting the findings are available from the corresponding author upon reasonable request.

## References

1. US Preventive Services Task Force. Screening for colorectal cancer: US Preventive Services Task Force recommendation statement. JAMA. 2021;325(19):1965–1977. doi:10.1001/jama.2021.6238.

2. Centers for Medicare & Medicaid Services. Medicare Program; Contract Year 2028 Policy and Technical Changes to the Medicare Advantage Program, Medicare Prescription Drug Benefit Program, and Programs of All-Inclusive Care for the Elderly. Proposed rule CMS-4214-P2. Fed Regist. 2026;91:76314–76587. https://www.govinfo.gov/content/pkg/FR-2026-11-25/html/2026-23960.htm

3. Minchin M, Roland M, Richardson J, Rowark S, Guthrie B. Quality of care in the United Kingdom after removal of financial incentives. N Engl J Med. 2018;379:948–957. doi:10.1056/NEJMsa1801495.

4. Lester H, Schmittdiel J, Selby J, et al. The impact of removing financial incentives from clinical quality indicators: longitudinal analysis of four Kaiser Permanente indicators. BMJ. 2010;340:c1898. doi:10.1136/bmj.c1898.

5. Knudsen AB, Trentham-Dietz A, Kim JJ, et al. Estimated US cancer deaths prevented with increased use of lung, colorectal, breast, and cervical cancer screening. JAMA Netw Open. 2023;6(11):e2344698. doi:10.1001/jamanetworkopen.2023.44698.

6. Vahdat V, Alagoz O, Chen JV, Saoud L, Borah BJ, Limburg PJ. Calibration and validation of the Colorectal Cancer and Adenoma Incidence and Mortality (CRC-AIM) microsimulation model using deep neural networks. Med Decis Making. 2023;43(6):719–736. doi:10.1177/0272989X231184175.

7. Sabatino SA, Thompson TD, Croswell JM, et al. Use of cancer screening tests, United States, 2023. Prev Chronic Dis. 2025;22:250139. doi:10.5888/pcd22.250139. Table 2.

8. National Cancer Institute. Cancer Trends Progress Report: Colorectal Cancer Screening. Accessed December 3, 2026. https://progressreport.cancer.gov/detection/colorectal_cancer.

9. Freed M, Biniek JF, Damico A, Ochieng N, Neuman T. Medicare Advantage in 2026: Enrollment Update and Key Trends. KFF. Published June 5, 2026. Updated July 1, 2026. https://www.kff.org/medicare/medicare-advantage-in-2026-enrollment-update-and-key-trends/

10. National Committee for Quality Assurance. HEDIS Measurement Year 2027 Post-Public Comment Summary Report. Accessed December 7, 2026. https://www.ncqa.org/about-ncqa/contact-us/public-comments/hedis-measurement-year-2027-post-public-comment-summary-report/

11. National Cancer Institute. SEER*Explorer: An interactive website for SEER cancer statistics. Surveillance Research Program. SEER incidence data (through 2023) and U.S. mortality data (through 2024). Accessed December 18, 2026. https://seer.cancer.gov/statistics-network/explorer/.

